# Violent discipline of children aged 1 to 14 years in Bangladesh between 2019 and 2025: a decomposition of change in two nationally representative surveys

**DOI:** 10.64898/2026.12.20.26371052

**Authors:** Mohammad Khalid Hasan, Ashika Sultana, S. M. Ashraful Haque, Suraiya Akter Jemy, Raihan Kamal Galib, S M Raysul Haque, Kamran ul Baset

## Abstract

Violent discipline is one of the most common forms of violence against children, and Bangladesh has one of the highest recorded levels. Whether it is falling or rising, and why, is unknown, because the two most recent national surveys have not been compared. In this repeated cross-sectional study, we pooled the child discipline modules of the Bangladesh Multiple Indicator Cluster Surveys of 2019 and 2025 and analysed 96,085 children aged 1 to 14 years (48,937 in 2019 and 47,148 in 2025) with design-based methods. Any violent discipline in the past month fell from 88.9% (95% CI 88.5 to 89.2) to 85.7% (85.3 to 86.2), any physical punishment from 64.6% (64.0 to 65.2) to 59.0% (58.3 to 59.6), and severe physical punishment from 30.2% (29.6 to 30.7) to 25.0% (24.4 to 25.5). After adjustment for child age and sex, residence, mother’s education, wealth and division, the odds of any violent discipline in 2025 were 0.73 times those in 2019 (0.69 to 0.77, P<0.001), an absolute fall of 3.5 percentage points (2.9 to 4.0). Use of any non-violent method did not change (adjusted odds ratio 0.98, 0.93 to 1.04, P=0.60), arguing against a general fall in reporting. Caregiver belief that physical punishment is needed fell from 35.1% to 32.9% (adjusted odds ratio 0.92, 0.88 to 0.96, P<0.001). Changes in population composition would by themselves have raised prevalence by 0.27 points (0.11 to 0.46); the whole fall was attributable to changed behaviour within population strata (3.38 points, 2.80 to 3.92). The change ranged from a fall of 12.6 points in Sylhet to a rise of 3.7 points in Barishal and was concentrated in wealthier households. Violent discipline in Bangladesh is falling because caregivers have changed their practice, not because the population has changed, but it remains almost universal and has changed little among the poorest households.

## Introduction

Violent discipline, the use of physical force or verbal aggression to correct a child’s behaviour, is the most common form of violence that children experience, and most of it happens at home. UNICEF estimates that about 400 million children under five years of age, six in every ten, experience psychological aggression or physical punishment at home each month [1,2]. Physical punishment is not harmless. A meta-analysis covering 160,927 children linked spanking with more aggression, more behaviour problems and poorer mental health, with effects like those of physical abuse [3]. A recent meta-analysis of 189 studies from 92 low- and middle-income countries found the same harms and found them specific to physical punishment and psychological aggression rather than to non-violent discipline [4]. Protection from physical punishment is among the elements of nurturing care that fewest children in these countries receive [5], and ending all violence against children by 2030 is a Sustainable Development Goal target [6].

Bangladesh has one of the highest recorded levels of violent discipline. In the 2019 Multiple Indicator Cluster Survey (MICS), about 89% of children aged 1 to 14 years experienced violent discipline, 86% psychological aggression and 65% physical punishment [7]. Caregiver belief that physical punishment is needed was the strongest correlate of psychological aggression [8], and mothers who had experienced physical violence had nearly three times the odds of physically disciplining their children [9]. Corporal punishment has been unlawful in educational institutions since a High Court judgment in 2011 [10], but the Children Act 2013 did not prohibit it at home, and as of 2024 it remained lawful there [11,12].

However, every published Bangladeshi analysis uses a single survey round, so whether violent discipline is changing is unknown [7,8,9]. A fall in national prevalence can have two different causes. The population may have become more educated, wealthier and more urban, so that more children live in households where violent discipline was always less common, or caregivers within the same kind of household may have changed what they do. Only the second shows a shift in practice that programmes for caregivers could influence. A fall may also reflect less willingness to report a practice that has become less acceptable. A study that compared two MICS rounds in eight countries found that reported corporal punishment fell in only three of them [13], but it did not separate a changed population from changed practice, and no such comparison has been made for Bangladesh.

We therefore compared the Bangladesh MICS 2019 and 2025 to estimate the change in violent discipline among children aged 1 to 14 years, to examine whether the change differed across subgroups, to separate the effect of a changing population from changed behaviour within population groups, and to assess, using non-violent methods and caregiver attitudes as checks, whether any fall reflects practice rather than reporting.

## Materials and methods

### Study design and data source

This was a secondary analysis of two rounds of a repeated nationally representative cross-sectional household survey. The Multiple Indicator Cluster Survey programme is implemented by national statistical offices with UNICEF technical support and uses standard questionnaires, standard indicator definitions and a stratified multistage cluster sample design [14]. In Bangladesh the surveys are conducted by the Bangladesh Bureau of Statistics. We used the 2019 round and the 2025 round [15,16]. The 2019 round collected data between 19 January and 1 June 2019 from 61,242 interviewed households across all 64 districts [15,17], and the 2025 round, the seventh in the series, collected data between January and June 2025 from 61,207 of 62,980 sampled households across all 64 districts and three city corporations [16]. Both rounds sample enumeration areas as primary sampling units within strata defined by division and by urban or rural residence and then sample households systematically within each selected enumeration area. Each round carries its own sampling weights, which we used as supplied and did not rescale or pool.

The child discipline module is administered in two places in each round. For children under five years of age the module (prefix UCD) forms part of the questionnaire for children under five, and for children aged 5 to 17 years the module (prefix FCD) forms part of the questionnaire for children aged 5 to 17, in which one child in that age band is selected at random per household. In both rounds the module is put to the mother or primary caretaker about one randomly selected child, and the eleven acts are worded identically. We used both module files in both rounds, which is what the standard indicator for children aged 1 to 14 years requires.

### Participants

We included children aged 1 to 14 completed years whose mother or caretaker gave a valid answer to at least one of the eleven discipline acts and whose record carried a non-zero survey weight. We excluded records in which the module had not been administered, or no act had a valid answer, records outside the 1 to 14 year age range or with age not recorded, and records with a zero survey weight. Fig 1 shows the selection and the number excluded at each step for each round and each questionnaire, together with the denominator used in each analysis.

**Fig 1.**
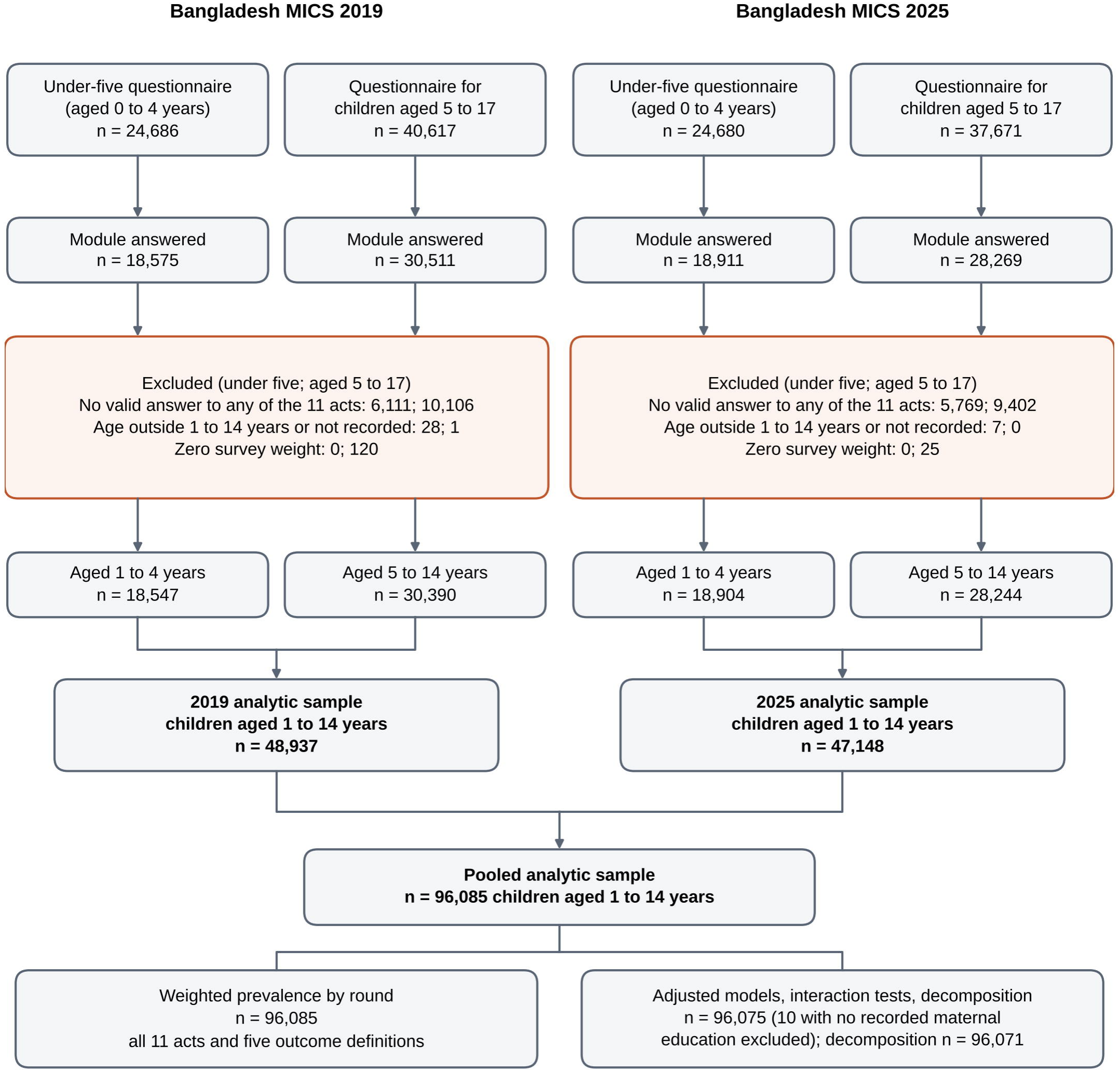
Selection of the analytic sample from the child discipline modules of the Bangladesh Multiple Indicator Cluster Surveys of 2019 and 2025.

### Operational definitions

*Violent discipline:* any of the eight violent acts below reported in the month before interview. *Psychological aggression:* the child was shouted at, yelled at or screamed at, or was called dumb, lazy or another name of that kind, in the month before interview.

*Any physical punishment:* the child was shaken; spanked, hit or slapped on the bottom with a bare hand; hit on the bottom or elsewhere with an object; hit or slapped on the face, head or ears; hit or slapped on the hand, arm or leg; or beaten up, that is hit over and over as hard as one could, in the month before interview.

*Severe physical punishment:* the child was hit or slapped on the face, head or ears, or was beaten up, that is hit over and over as hard as one could, in the month before interview.

*Any non-violent method:* the child had privileges taken away, was explained why the behaviour was wrong, or was given something else to do, in the month before interview.

*Caregiver attitude:* the mother or primary caretaker answered that physical punishment is needed to bring up, raise or educate a child properly.

*Survey round:* the exposure of interest, taking the value 2019 or 2025 according to which survey a child was interviewed in.

### Covariates and harmonisation between rounds

We adjusted for the child’s age in completed years and age group (1 to 4, 5 to 9 and 10 to 14 years), the child’s sex, place of residence (urban or rural), mother’s education, household wealth quintile and division. We chose these covariates in advance because each may be associated with violent discipline and each changed in distribution between the rounds, so each could explain part of any trend.

Before any analysis we compared the value labels of every covariate between the two data files. Place of residence, division, household wealth quintile, child sex and child age are coded identically in the two rounds. Mother’s education is not. The 2019 file codes four levels, pre-primary or none, primary, secondary and higher secondary or above, while the 2025 file codes six, pre-primary or none, primary, lower secondary, secondary, higher secondary and higher. Pooling the raw codes would therefore equate the 2019 category secondary with the 2025 category lower secondary, and the 2019 category higher secondary or above with the 2025 category secondary. We harmonised the variable to the four levels that both rounds support, combining the 2025 categories lower secondary and secondary into secondary, and higher secondary and higher into higher secondary or above. All results reported here use the harmonised variable. Household wealth quintiles are constructed within each survey round from that round’s own asset data, so a quintile shows a household’s position in the national distribution at that time rather than a fixed standard of living.

### Statistical analysis

All estimation accounted for the complex survey design, applying each round’s sampling weight and treating the stratum and the primary sampling unit as nested within round, so that no cluster was shared across rounds. Variances were obtained by Taylor linearisation and degrees of freedom were taken as the number of primary sampling units minus the number of strata. Prevalence is reported with 95% confidence intervals formed as the estimate plus and minus the 97.5th percentile of the t distribution on those degrees of freedom times the design-based standard error, which were 3,092 degrees of freedom in 2019 and 3,018 in 2025.

For each outcome we fitted a survey-weighted logistic regression on the pooled rounds with survey round as the exposure and the covariates above as adjustment, and we report the adjusted odds ratio for 2025 against 2019 with its 95% confidence interval and exact P value. Because an odds ratio is a poor guide to the public health size of a change when prevalence is high, we also report an adjusted risk difference obtained by marginal standardisation, predicting the outcome for every child in the pooled sample first as if interviewed in 2019 and then as if interviewed in 2025 and taking the weighted mean difference, with standard errors by the delta method.

To test whether the change differed between subgroups, we added the product of survey round and each of six characteristics in turn (the child’s age group, the child’s sex, place of residence, mother’s education, household wealth quintile and division) to the adjusted model and tested the added terms jointly with a design-based Wald test. We report these tests for all five outcomes, we interpret subgroup-specific estimates only where the corresponding interaction test reached P<0.05, and we treat all subgroup findings as exploratory because no adjustment was made for the number of tests.

To separate a changed population from changed behaviour we used a decomposition in the tradition of Oaxaca and Blinder, implemented by direct standardisation [18,19]. We fitted the covariate model to the 2019 round alone, applied the resulting coefficients to the covariate values of the 2025 round, and took the weighted mean predicted probability as a counterfactual prevalence: the prevalence that would have been observed in 2025 if caregivers in each stratum had behaved as they did in 2019 but the population had the composition it had in 2025. The difference between that counterfactual and the observed 2019 prevalence is the composition component, and the difference between the observed 2025 prevalence and the counterfactual is the behaviour component. Confidence intervals for the components are the 2.5th and 97.5th percentiles of 400 cluster bootstrap replicates that resampled primary sampling units with replacement within stratum within round, which preserves the design [20].

Two features of the analysis address the possibility that an apparent fall reflects reporting rather than practice. The first is an internal control: caregivers were asked about three non-violent methods in the same module, in the same interview and with the same wording in both rounds. A general decline in willingness to describe disciplinary acts would be expected to depress reporting of non-violent methods as well, whereas a change confined to the violent acts would not. The second is the caregiver attitude item, which measures a stated belief rather than a reported act and was collected from the mother or caretaker in both rounds. Neither check fully excludes differential reporting, which we consider in the Discussion.

Analyses were complete case. Children with a missing value on any covariate were dropped from the adjusted models, and the number dropped is given in Fig 1. Analyses were carried out in Python 3.13.18 with numpy 2.5.3, pandas 3.0.5 and scipy 1.18.1, using design-based estimators written for this study and validated against the published 2019 estimates [7]; the code is available as described under data availability.

### Ethics

This analysis used fully anonymised, de-identified public-use data files from the Multiple Indicator Cluster Survey programme. Ethical approval for each survey and informed consent from respondents were obtained by the implementing agency at the time of data collection. No additional ethical approval was required for this secondary analysis.

### Reporting

We report this study in accordance with the Strengthening the Reporting of Observational Studies in Epidemiology (STROBE) statement for cross-sectional studies [21], with the additional survey-design items that secondary analyses of Multiple Indicator Cluster Survey data require. The completed checklist is given in S1 Checklist.

### Use of artificial intelligence

Claude (anthropic) was used to assist in language editing, clarity enhancement, and formatting of this manuscript. The authors reviewed, verified, and approved all content to ensure accuracy and integrity. No AI tool was used for data analysis, interpretation, or the generation of scientific findings.

## Results

Among 24,686 under-five records and 40,617 records of children aged 5 to 17 years in 2019, and 24,680 and 37,671 respectively in 2025, the child discipline module was answered for 18,575 and 30,511 children in 2019 and for 18,911 and 28,269 in 2025 (Fig 1). After excluding children outside the 1 to 14 year age range or with age not recorded (28 and 1 in 2019, 7 and 0 in 2025) and children with a zero-survey weight (120 in 2019 and 25 in 2025), the analytic sample comprised 48,937 children in 2019 and 47,148 in 2025, 96,085 in total. Ten children in 2025 had no recorded maternal education and were dropped from the adjusted models, which were therefore fitted to 96,075 children, and the decomposition was fitted to the 96,071 children with complete data on all five outcomes.

Children of the 2025 sample was younger than the 2019 sample (Table 1), with 29.6% of children aged 1 to 4 years compared with 26.4% in 2019 and 34.2% aged 10 to 14 years compared with 38.0%, and the mean age fell from 7.7 to 7.3 years. The population was more in urban, 28.7% against 20.5%, and mothers had more schooling, with 11.9% having pre-primary education or none compared with 21.7% in 2019 and 16.0% having higher secondary education or above compared with 9.9%. The distribution across wealth quintiles and across divisions was similar in the two rounds, as expected from the way those variables are constructed and sampled. The sample was drawn from 3,220 clusters in 2019 and 3,149 in 2025.

**Table 1.** Characteristics of children aged 1 to 14 years in the Bangladesh Multiple Indicator Cluster Surveys of 2019 and 2025.

| **Characteristic** | **MICS 2019** | **MICS 2025** |
|---|---|---|
| **Children, n** | 48,937 | 47,148 |
| **Weighted n** | 69,993 | 63,659 |
| **Sample clusters, n** | 3,220 | 3,149 |
| **Child age group, %** |  |  |
| 1 to 4 years | 26.4 | 29.6 |
| 5 to 9 years | 35.6 | 36.2 |
| 10 to 14 years | 38.0 | 34.2 |
| **Mean child age, years** | 7.7 | 7.3 |
| **Child sex, %** |  |  |
| Male | 50.5 | 51.1 |
| Female | 49.5 | 48.9 |
| **Place of residence, %** |  |  |
| Urban | 20.5 | 28.7 |
| Rural | 79.5 | 71.3 |
| **Mother's education, %** |  |  |
| Pre-primary or none | 21.7 | 11.9 |
| Primary | 27.3 | 23.0 |
| Secondary | 41.0 | 49.1 |
| Higher secondary or above | 9.9 | 16.0 |
| **Household wealth quintile, %** |  |  |
| Poorest | 22.9 | 21.6 |
| Second | 21.0 | 20.1 |
| Middle | 18.9 | 19.4 |
| Fourth | 18.5 | 19.6 |
| Richest | 18.7 | 19.2 |
| **Division, %** |  |  |
| Barishal | 5.9 | 5.5 |
| Chattogram | 21.6 | 23.0 |
| Dhaka | 23.5 | 24.4 |
| Khulna | 10.1 | 9.9 |
| Mymensingh | 7.8 | 8.2 |
| Rajshahi | 11.7 | 11.3 |
| Rangpur | 10.8 | 10.7 |
| Sylhet | 8.6 | 7.0 |

Percentages are weighted and are column percentages within each round. Mother’s education is the harmonised four-level variable described in the Methods. Wealth quintiles are constructed within each round from that round’s own asset data. No significance tests are reported for this table.

All four violent outcomes were less common in 2025 than in 2019 (Table 2, Fig 2). Any violent discipline in the month before interview fell from 88.9% (95% CI 88.5 to 89.2) in 2019 to 85.7% (85.3 to 86.2) in 2025, psychological aggression from 86.3% (85.9 to 86.8) to 83.3% (82.9 to 83.8), any physical punishment from 64.6% (64.0 to 65.2) to 59.0% (58.3 to 59.6) and severe physical punishment from 30.2% (29.6 to 30.7) to 25.0% (24.4 to 25.5). Use of any non-violent method was 86.9% (86.5 to 87.3) in 2019 and 86.9% (86.4 to 87.4) in 2025.

**Table 2.** Weighted prevalence of each discipline outcome in the month before interview, and the adjusted change between survey rounds.

| **Outcome** | **MICS 2019, % (95% CI)** | **MICS 2025, % (95% CI)** | **aOR (95% CI)** | **P value** | **Adjusted risk difference, pp (95% CI)** |
|---|---|---|---|---|---|
| Any violent discipline | 88.9 (88.5 to 89.2) | 85.7 (85.3 to 86.2) | 0.73 (0.69 to 0.77) | <0.001 | -3.5 (-4.0 to -2.9) |
| Psychological aggression | 86.3 (85.9 to 86.8) | 83.3 (82.9 to 83.8) | 0.77 (0.74 to 0.81) | <0.001 | -3.2 (-3.9 to -2.6) |
| Any physical punishment | 64.6 (64.0 to 65.2) | 59.0 (58.3 to 59.6) | 0.72 (0.70 to 0.75) | <0.001 | -7.0 (-7.8 to -6.1) |
| Severe physical punishment | 30.2 (29.6 to 30.7) | 25.0 (24.4 to 25.5) | 0.75 (0.72 to 0.78) | <0.001 | -5.5 (-6.3 to -4.7) |
| Any non-violent method | 86.9 (86.5 to 87.3) | 86.9 (86.4 to 87.4) | 0.98 (0.93 to 1.04) | 0.600 | -0.2 (-0.8 to +0.5) |

aOR, adjusted odds ratio for MICS 2025 against MICS 2019; pp, percentage points. n = 48,937 children in 2019 and 47,148 in 2025 for prevalence; n = 96,072 to 96,075 for the adjusted models, depending on the outcome (S1 Table). Models adjust for the child’s age in years and age group, the child’s sex, place of residence, mother’s education, household wealth quintile and division. Variances by Taylor linearisation with strata and primary sampling units. Risk differences by marginal standardisation with delta-method standard errors. P values are two-sided from the design-based t test, floored at <0.001.

**Fig 2.**
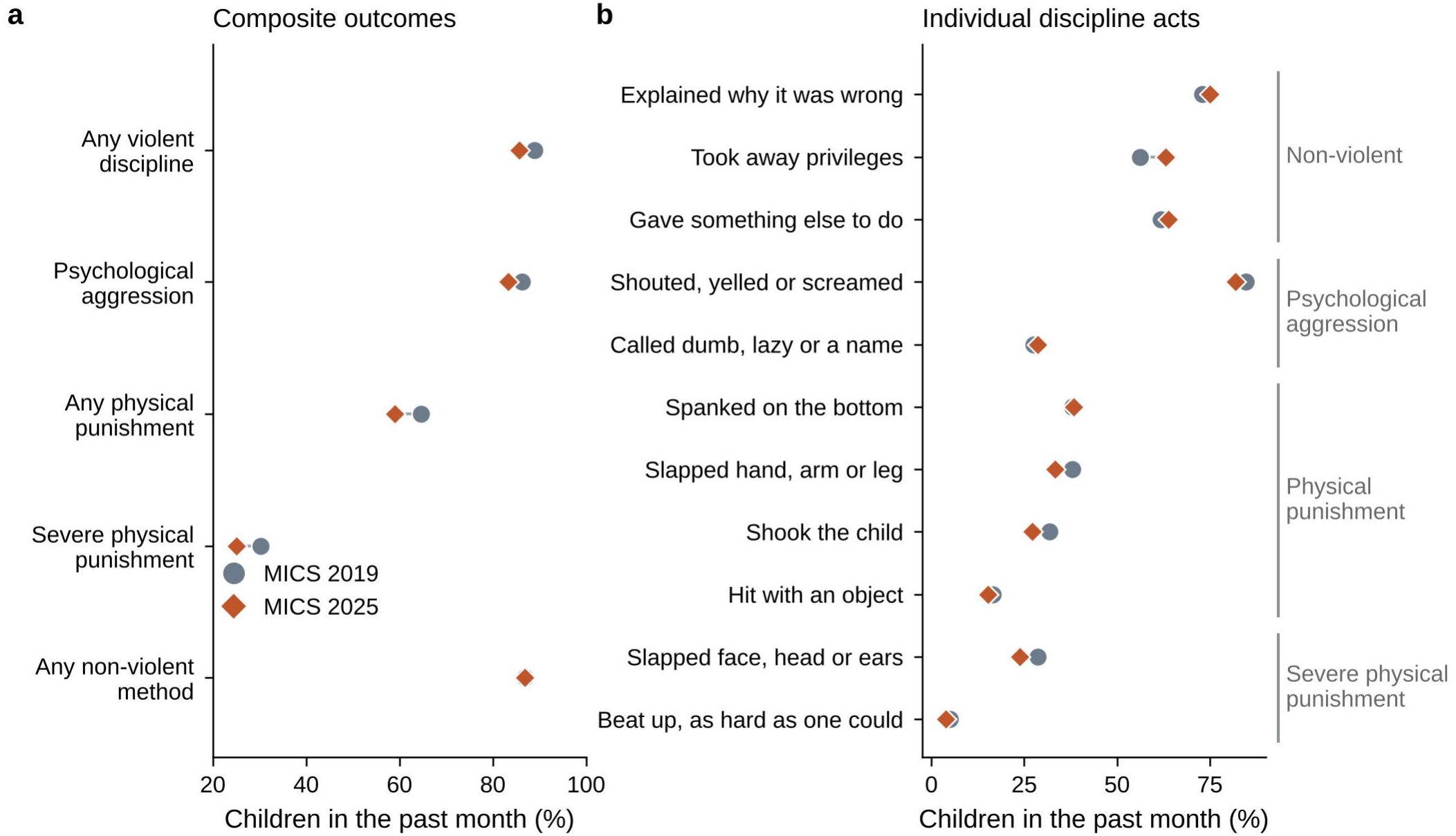
Weighted prevalence of discipline in the month before interview, by survey round.

Most of the individual violent acts also became less common (Fig 2b; S2 Table). Among the violent acts, being hit or slapped on the hand, arm or leg fell from 38.0% to 33.2%, being hit or slapped on the face, head or ears from 28.6% to 23.8%, being shaken from 31.8% to 27.1%, being hit with an object from 16.6% to 15.2%, being beaten up from 5.0% to 3.8% and being shouted, yelled or screamed at from 84.7% to 81.9%. Two violent acts did not fall: being spanked, hit or slapped on the bottom with a bare hand was 38.0% in 2019 and 38.4% in 2025, and being called dumb, lazy or another name of that kind was 27.5% and 28.7%. Among the non-violent acts, taking away privileges rose from 56.2% to 63.1%, explaining why the behaviour was wrong from 72.9% to 74.9% and giving the child something else to do from 61.8% to 63.8%.

After adjustment for the child’s age in years and age group, the child’s sex, place of residence, mother’s education, household wealth quintile and division, any violent discipline was less likely in 2025 than in 2019 (Table 2, Fig 3a; aOR 0.73, 95% CI 0.69 to 0.77, P<0.001), as were psychological aggression (aOR 0.77, 0.74 to 0.81, P<0.001), any physical punishment (aOR 0.72, 0.70 to 0.75, P<0.001) and severe physical punishment (aOR 0.75, 0.72 to 0.78, P<0.001). On the absolute scale the adjusted change was a fall of 3.5 percentage points (4.0 to 2.9) for any violent discipline, 3.2 points (3.9 to 2.6) for psychological aggression, 7.0 points (7.8 to 6.1) for any physical punishment and 5.5 points (6.3 to 4.7) for severe physical punishment. Use of any non-violent method was not different between the rounds (aOR 0.98, 0.93 to 1.04, P=0.60; adjusted change 0.2 percentage points, 0.8 lower to 0.5 higher). Full model coefficients for every outcome are given in S1 Table.

**Fig 3.**
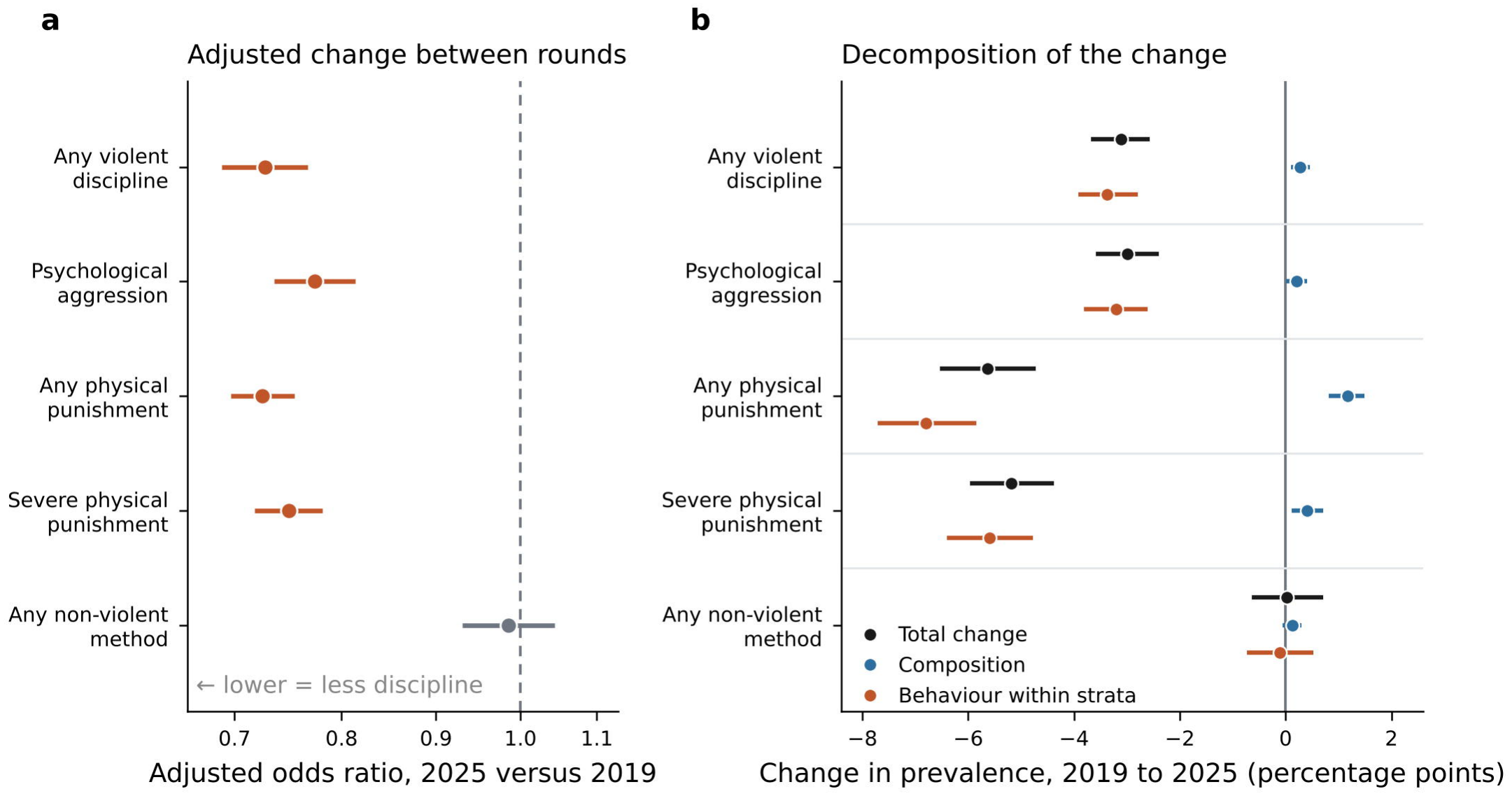
Adjusted change between survey rounds and its decomposition.

The proportion of children whose mother or caretaker said that physical punishment is needed to bring up a child properly fell from 35.1% (34.5 to 35.8) in 2019 to 32.9% (32.2 to 33.7) in 2025, and was lower in 2025 after adjustment for the same covariates (aOR 0.92, 0.88 to 0.96, P<0.001; adjusted change 1.9 percentage points, 2.9 to 0.9). The item was not recorded for 24.7% of children in 2019 and 27.1% in 2025. Any violent discipline was reported for 93.9% of children in 2019 and 92.4% in 2025 where the caregiver endorsed physical punishment, against 84.8% and 81.3% where the caregiver did not.

The change in any violent discipline differed by division (Table 3, Fig 4; Wald chi-square 179.26 on 7 df, P<0.001), by household wealth quintile (20.95 on 4 df, P<0.001), by the child’s age group (14.95 on 2 df, P<0.001) and by place of residence (5.74 on 1 df, P=0.017), but not by mother’s education (2.25 on 3 df, P=0.52) or the child’s sex (3.01 on 1 df, P=0.083). Across divisions the change ranged from a fall of 12.6 percentage points in Sylhet (89.0% to 76.4%) and 7.6 points in Khulna (91.9% to 84.3%) to a rise of 3.7 points in Barishal (79.8% to 83.4%), with Rangpur and Mymensingh essentially unchanged. Across wealth quintiles the fall was 5.3 percentage points in the richest quintile (87.9% to 82.6%) and 0.9 points in the poorest (89.0% to 88.1%). Across age groups the fall was 4.8 percentage points among children aged 10 to 14 years (85.7% to 80.9%), 2.8 points among those aged 5 to 9 years (92.6% to 89.8%) and 2.0 points among those aged 1 to 4 years (88.3% to 86.3%). For use of any non-violent method the change differed most strongly by age group (114.30 on 2 df, P<0.001): use rose by 4.7 percentage points among children aged 1 to 4 years (79.2% to 83.8%) while falling by 1.1 points among those aged 5 to 9 years and by 2.0 points among those aged 10 to 14 years.

**Table 3.** Design-based Wald tests of whether the change between survey rounds differed by child and household characteristic.

| **Outcome** | **Child age group** | **Child sex** | **Urban residence** | **Mother's education** | **Household wealth quintile** | **Division** |
|---|---|---|---|---|---|---|
| Any violent discipline | 14.95 (2); <0.001 | 3.01 (1); 0.083 | 5.74 (1); 0.017 | 2.25 (3); 0.523 | 20.95 (4); <0.001 | 179.26 (7); <0.001 |
| Psychological aggression | 17.08 (2); <0.001 | 1.64 (1); 0.201 | 7.43 (1); 0.006 | 1.93 (3); 0.586 | 18.94 (4); <0.001 | 135.84 (7); <0.001 |
| Any physical punishment | 9.86 (2); 0.007 | 0.13 (1); 0.720 | 0.25 (1); 0.620 | 7.81 (3); 0.050 | 4.59 (4); 0.332 | 263.03 (7); <0.001 |
| Severe physical punishment | 1.65 (2); 0.439 | 0.01 (1); 0.922 | 7.16 (1); 0.007 | 4.36 (3); 0.225 | 25.34 (4); <0.001 | 147.23 (7); <0.001 |
| Any non-violent method | 114.30 (2); <0.001 | 0.09 (1); 0.760 | 13.59 (1); <0.001 | 2.88 (3); 0.410 | 12.13 (4); 0.016 | 175.86 (7); <0.001 |

Each cell gives the Wald chi-square statistic, the degrees of freedom in parentheses and the P value, for the joint test of the product terms between survey round and that characteristic added to the adjusted model of Table 2. No adjustment was made for multiple testing and these tests are exploratory.

**Fig 4.**
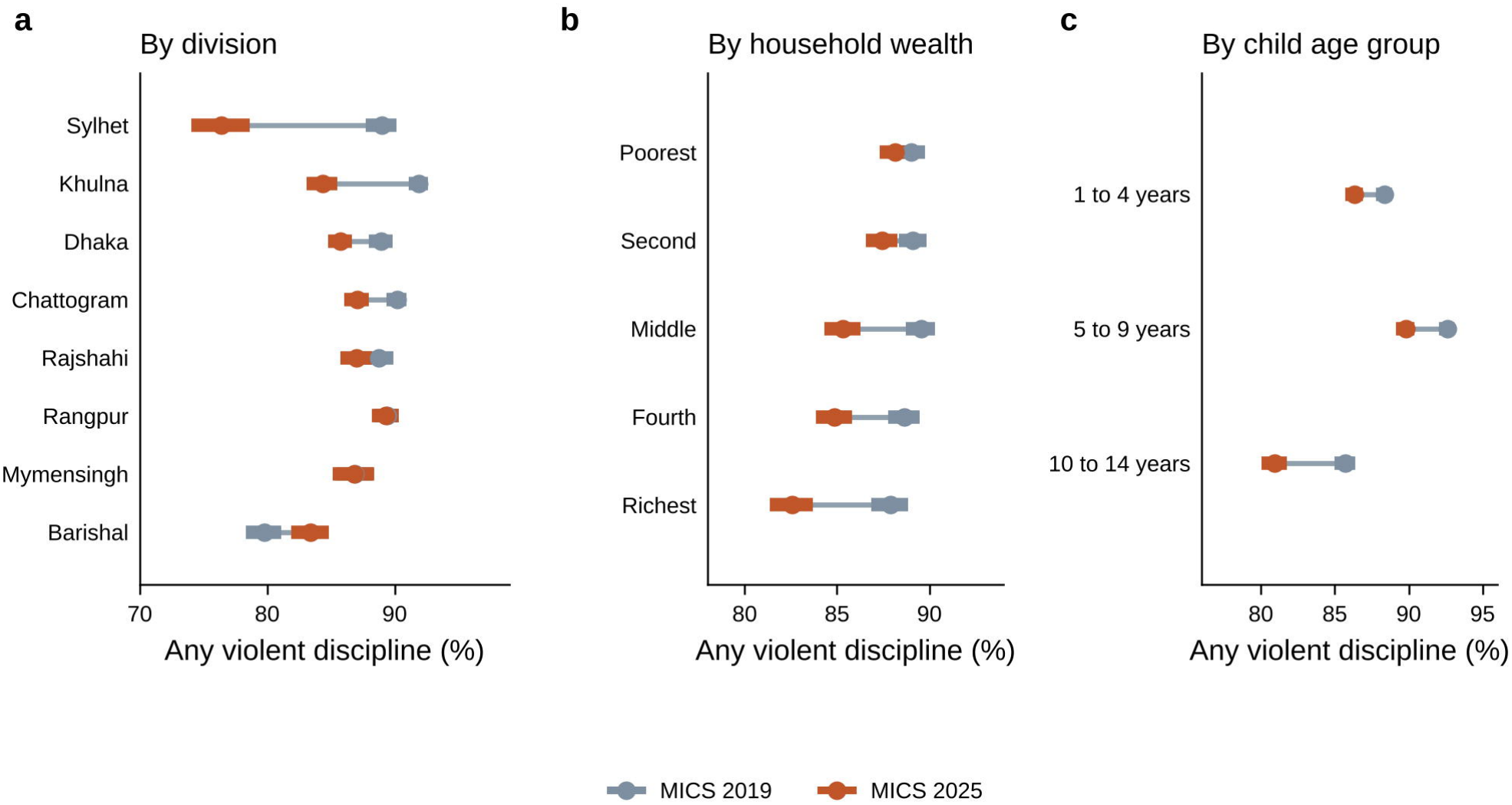
Weighted prevalence of any violent discipline by survey round by division, household wealth quintile and child age group.

Changes in the composition of the population did not explain the fall (Table 4, Fig 3b). For any violent discipline the total fall of 3.11 percentage points (2.57 to 3.68) comprised a composition component of plus 0.27 points (0.11 to 0.46) and a behaviour component of minus 3.38 points (2.80 to 3.92). The composition component was positive for every violent outcome: plus 0.21 points (0.01 to 0.40) for psychological aggression, plus 1.17 points (0.82 to 1.49) for any physical punishment and plus 0.41 points (0.11 to 0.71) for severe physical punishment, against behaviour components of minus 3.20 points (2.60 to 3.81), minus 6.80 points (5.85 to 7.71) and minus 5.59 points (4.78 to 6.41) respectively. For use of any non-violent method neither component differed from zero (composition plus 0.13 points, 0.06 lower to 0.30 higher; behaviour minus 0.11 points, 0.72 lower to 0.52 higher).

**Table 4.** Decomposition of the change in prevalence between 2019 and 2025 into a compositional and a behavioural component.

| **Outcome** | **Total change, pp (95% CI)** | **Composition, pp (95% CI)** | **Behaviour within strata, pp (95% CI)** |
|---|---|---|---|
| Any violent discipline | -3.11 (-3.68 to -2.57) | +0.27 (+0.11 to +0.46) | -3.38 (-3.92 to -2.80) |
| Psychological aggression | -2.99 (-3.59 to -2.39) | +0.21 (+0.01 to +0.40) | -3.20 (-3.81 to -2.60) |
| Any physical punishment | -5.64 (-6.53 to -4.72) | +1.17 (+0.82 to +1.49) | -6.80 (-7.71 to -5.85) |
| Severe physical punishment | -5.18 (-5.97 to -4.38) | +0.41 (+0.11 to +0.71) | -5.59 (-6.41 to -4.78) |
| Any non-violent method | +0.02 (-0.64 to +0.71) | +0.13 (-0.06 to +0.30) | -0.11 (-0.72 to +0.52) |

pp, percentage points.

## Discussion

In this study, violent discipline of children aged 1 to 14 years in Bangladesh fell between 2019 and 2025 on every form of violence, most for physical and severe physical punishment. Use of non-violent methods did not change, and caregiver belief that physical punishment is needed declined. The changed composition of the population did not explain the fall, which came from changed behaviour within population groups. The fall was uneven across divisions and was concentrated in wealthier households.

Our 2019 estimates were similar to those reported by Mim and Masud from the same survey round, who found any violent discipline in 88.8% of children [7], which supports our construction of the outcomes. The fall we observed is consistent with a study that compared two MICS rounds in eight countries, in which reported corporal punishment fell in three [13]. In contrast, earlier Bangladeshi surveys showed a rise, from 82.3% in 2012 to 2013 to 88.8% in 2019 [7,15], so the 2025 estimate is the first fall in the series. The legal changes since 2011 applied to schools rather than homes [10,11,12], so they are unlikely to explain it. Rising maternal schooling, mass media and parenting programmes are possible contributors that this design cannot separate.

Severe and visible acts, such as hitting on the face or head and beating, became less common, but spanking with a bare hand did not change and name-calling rose slightly. Lansford and colleagues similarly found that severe corporal punishment fell in more countries than corporal punishment as a whole [13]. This may be because campaigns have redefined harsh acts as abuse while ordinary spanking remains accepted, or because extreme acts had more room to fall. Programmes for caregivers in Bangladesh should therefore address spanking explicitly.

The fall is unlikely to be explained by reporting alone. Caregivers reported non-violent methods in the same module and with identical wording, and their use did not change, whereas a general reluctance to describe discipline would have lowered both. The fall in caregiver belief that physical punishment is needed points in the same direction. Islam and colleagues found that this belief was the strongest correlate of psychological aggression in 2019 [8], and Fahim and colleagues found that disciplinary beliefs carried most of the link between mothers’ own experience of violence and their physical discipline of children [9]; a fall in both belief and practice is what a real change in norms would look like. However, social desirability affects beliefs as well as acts, so differential reporting cannot be excluded, and if acceptability fell faster than practice, we have overestimated the fall.

The fall was large in Sylhet (12.6 percentage points) and Khulna (7.6 points), absent in Rangpur and Mymensingh, and reversed in Barishal, and it was more than five times larger in the richest than in the poorest quintile. In the 2019 round, Mim and Masud found higher risk in poorer households and in Khulna and Chattogram [7]; our findings suggest that this geography is shifting and that the gap between rich and poor households has widened. We have no data on where programmes were delivered, so the reasons are unclear; differences in urbanisation, migration and access to schooling and media are possible explanations. These subgroup findings come from interaction tests that were not adjusted for multiple comparisons and should be treated as exploratory.

The decomposition showed that the 2025 population, being younger, more urban, wealthier and with better-educated mothers, would by itself have had slightly more violent discipline, mainly because of the larger share of children aged 1 to 4 years. The whole fall therefore came from changed behaviour within population groups. This differs from a purely developmental explanation, in which violent discipline falls as income and schooling rise. Because the gains rest on caregivers’ choices rather than on a lasting change in the population, they could be reversed, and continued monitoring is needed.

### Strengths and limitations

This study has several strengths. It compared two large nationally representative surveys that used an identical, internationally standardised module, and it used both module files so that the full 1 to 14 year age range was covered. With 96,085 children from 6,369 clusters, the estimates were precise, and all analyses accounted for the survey design. Our 2019 estimates closely matched published figures, and we harmonised mother’s education after finding that it was coded differently in the two rounds. The non-violent internal control, the attitude item and the decomposition with cluster bootstrap intervals go beyond a simple comparison of prevalence.

This study also has limitations. First, it compares two independent cross-sections, so it describes change at the population level and cannot identify its causes. Second, all outcomes are caregiver reports of the past month and are subject to recall and social desirability bias; the non-violent control reduces but does not remove this threat. Third, the module refers to one randomly selected child per household. Fourth, the attitude item was missing for about a quarter of children, and the complete-case analysis assumes these data were missing at random. Fifth, wealth quintiles are relative positions within each round, and harmonising mother’s education to four levels may leave residual confounding. Sixth, the 30 interaction tests were not adjusted for multiple comparisons, so the subgroup results are exploratory. Finally, we did not model interviewer effects, which may affect the attitude item in particular.

### Conclusions

Violent discipline of children aged 1 to 14 years in Bangladesh fell between 2019 and 2025, with the largest falls in physical and severe physical punishment. The fall was not explained by changes in the population but by changed behaviour within population groups, and it was accompanied by a fall in caregiver belief that physical punishment is needed and no change in the use of non-violent methods. However, violent discipline remains almost universal, the poorest households and several divisions saw little change, and spanking with a bare hand did not decline. Parenting and child protection programmes should target spanking explicitly and reach the poorest households and the divisions that have not improved.

## Data Availability

The data analysed in this study are from the 2025 Bangladesh Multiple Indicator Cluster Survey (MICS). The data are available through the UNICEF MICS programme, subject to its data-access procedures and terms of use.

https://mics.unicef.org/surveys

## Acknowledgements

The authors acknowledge the Bangladesh Bureau of Statistics and UNICEF for conducting the 2025 Bangladesh Multiple Indicator Cluster Survey (MICS) and making the survey data available for research. We are grateful to the participating households and caregivers whose responses contributed to the survey.

## Author contributions

Conceptualization: MKH

Methodology: AS, MKH

Data analysis and interpretation: MKH, SAJ, SMAH

Writing draft: MKH, AS

Writing review and editing: SMRH, KUB

Guarantor: MKH

All authors have read and approved the content presented in the manuscript.

## Patient consent for publication

Not applicable.

## Patient and Public Involvement

Patients or the public were not involved in the design, or conduct, or reporting, or dissemination plans of our research.

## Ethics approval and consent to participate

This study was a secondary analysis of de-identified data from the 2025 Bangladesh Multiple Indicator Cluster Survey. The authors did not collect primary data from participants.

## Supporting information

**S1 Checklist**. STROBE checklist for cross-sectional studies, with the location of each item in this manuscript.

**S1 Table**. Full coefficients of every adjusted model, for all six outcomes, with adjusted odds ratios, 95% confidence intervals and P values for every covariate.

**S2 Table**. Weighted prevalence of each of the eleven individual discipline acts in each round, with 95% confidence intervals and the change in percentage points.

