## Supplementary material for "Violent discipline of children aged 1 to 14 years in Bangladesh between 2019 and 2025: a decomposition of change in two nationally representative surveys": Supplimentary table

**S2 Table. Weighted prevalence of each of the eleven individual discipline acts, by survey round.**

| **Discipline act** | **Group** | **MICS 2019, % (95% CI)** | **MICS 2025, % (95% CI)** | **Change, pp** |
| --- | --- | --- | --- | --- |
| A. Took away privileges | Non-violent | 56.2 (55.5 to 56.8) | 63.1 (62.4 to 63.8) | 7.0 |
| B. Explained why the behaviour was wrong | Non-violent | 72.9 (72.3 to 73.4) | 74.9 (74.3 to 75.5) | 2.0 |
| C. Shook the child | Physical punishment | 31.8 (31.3 to 32.4) | 27.1 (26.4 to 27.7) | -4.8 |
| D. Shouted, yelled at or screamed at the child | Psychological aggression | 84.7 (84.2 to 85.1) | 81.9 (81.4 to 82.4) | -2.7 |
| E. Gave the child something else to do | Non-violent | 61.8 (61.2 to 62.5) | 63.8 (63.2 to 64.5) | 2.0 |
| F. Spanked, hit or slapped on the bottom with a bare hand | Physical punishment | 38.0 (37.4 to 38.6) | 38.4 (37.8 to 39.0) | 0.4 |
| G. Hit on the bottom or elsewhere with an object | Physical punishment | 16.6 (16.1 to 17.1) | 15.2 (14.8 to 15.7) | -1.3 |
| H. Called the child dumb, lazy or another name | Psychological aggression | 27.5 (26.9 to 28.0) | 28.7 (28.1 to 29.3) | 1.3 |
| I. Hit or slapped on the face, head or ears | Severe physical punishment | 28.6 (28.0 to 29.1) | 23.8 (23.2 to 24.3) | -4.8 |
| J. Hit or slapped on the hand, arm or leg | Physical punishment | 38.0 (37.4 to 38.6) | 33.2 (32.6 to 33.8) | -4.8 |
| K. Beat the child up, that is hit over and over as hard as one could | Severe physical punishment | 5.0 (4.7 to 5.3) | 3.8 (3.5 to 4.0) | -1.2 |

pp, percentage points. Acts are reported for the month before interview. n = 48,937 children aged 1 to 14 years in 2019 and 47,148 in 2025. Confidence intervals are design-based and account for strata and primary sampling units. Acts F and J coincide to one decimal place in 2019 but are distinct estimates: spanking, hitting or slapping on the bottom with a bare hand was 38.00% (95% CI 37.41 to 38.60) and hitting or slapping on the hand, arm or leg was 38.04% (37.44 to 38.64). The group column gives the composite outcome each act contributes to; the two severe physical punishment acts also contribute to any physical punishment.
